# Post-discharge patient reported and health service outcomes following colorectal cancer surgery: Secondary outcomes from the RecoverEsupport randomised controlled trial

**DOI:** 10.64898/2026.12.02.26369528

**Authors:** Priscilla Viana da Silva, Erin Forbes, Anna Palazzi-Parsons, Emma Sansalone, Stephen Smith, Sancha Robinson, Kristy Fakes, Erin Nolan, Lucy Leigh, Sally-Anne Johnston, Rebecca Wyse

## Abstract

**Purpose:** Adherence to patient-led ERAS (Enhanced Recovery After Surgery) Guidelines, such as early mobilisation, eating and drinking, is suboptimal. Digital health interventions may increase adherence and improve recovery outcomes among cancer patients having surgery. However, evidence of their effectiveness following hospital discharge is limited. This randomised controlled trial aimed to assess the effectiveness of one such intervention, RecoverEsupport.

**Methods:** Patients having planned colorectal cancer surgery across two Australian hospitals were randomised via REDCap to receive the RecoverEsupport intervention, or usual care. This manuscript reports the secondary trial outcomes. It was hypothesised that, relative to controls, patients receiving RecoverEsupport would have higher quality of life (QLQ-C30) and quality of recovery (QoR-15), more days alive at home (DAH_30/90_), and less health service use (CSRI) post-discharge. Data were extracted from medical records and collected from patient-reported online surveys at 30- and 90-days post-surgery.

**Results:** Fifty-seven participants were recruited and randomised (58% consent), falling short of the recruitment target. Bayesian analysis found strong and moderate evidence of intervention superiority in increasing quality of life scores at 30-days [+5.42 QLQ-C30 points, Pr(superiority)=0.986] and 90-days respectively post-surgery [+3.85 QLQ-C30 points, Pr(superiority)=0.939], although uncertainty remained around the magnitude of the 90-day effect. There was little to no evidence of superiority in terms of quality of recovery, days alive at home, or health service use.

**Conclusions:** The RecoverEsupport digital health intervention may be effective in increasing quality of life for colorectal cancer patients up to 90-days post-surgery, but there was no evidence of improved health service outcomes.

**Trial registration:** ACTRN12621001533886 (https://www.anzctr.org.au/).

**Funding:** NHMRC [APP1169822], Cancer Institute NSW [2021/ECF1355].

## INTRODUCTION

Each year, almost 2 million people are diagnosed with colorectal cancer, and approximately 60-80% will have surgery. (1,2) While indicators measured during the hospital admission such as length of hospital stay and post-operative complications may provide an early indication of surgical recovery, many aspects of patient-centred recovery occur after hospital discharge. (3–5) As such, post-discharge patient-reported outcomes such as Quality of Recovery and Quality of Life can provide essential insights into the impact of surgery on the longer-term physical, emotional and social dimensions of recovery. Furthermore, post-discharge health service outcomes, such as emergency department presentations, hospital readmissions, and healthcare utilisation, provide important indicators of recovery from a health system perspective.

Enhanced Recovery After Surgery (ERAS) guidelines incorporate a combination of clinician-led interventions and patient-led behaviours to optimise recovery. (6–8) Adherence to these guidelines is associated with better recovery outcomes (9) and may facilitate recovery by promoting physical function, reducing symptom burden, and supporting patients’ confidence to self-manage recovery after discharge. However, despite this, adherence to the patient-led ERAS guidelines (e.g. early mobilisation, early eating and drinking) remains variable. (10) Emerging evidence suggests that Digital Health Interventions (DHI) can deliver support directly to patients to increase adherence to the patient-led ERAS guidelines. A recent systematic review of DHIs targeting ERAS adherence (11) identified only four controlled trials with colorectal patients (3 RCTs and 1 non-randomised study). (12–15) Most existing trials evaluated outcomes within 30-days of surgery, limiting understanding of whether benefits are sustained during the broader recovery period. Furthermore, none of these previous digital interventions were explicitly informed by behavioural theory, despite targeting patient ERAS behaviours. To our knowledge, no randomised trial of a theory-informed digital intervention for colorectal cancer surgery has evaluated recovery outcomes over a 90-day postoperative period. The RecoverEsupport digital health intervention was designed to address these gaps.

The effectiveness of RecoverEsupport was evaluated through a parallel-group RCT across two Australian hospitals. (16) Previous findings from the trial provided evidence consistent with benefit in terms of inpatient ERAS adherence (mobilisation and fluid intake) and quality of recovery within the hospital admission. (17) However, whether these early benefits translate into improved recovery and healthcare utilisation following hospital discharge remains unknown. Accordingly, this manuscript reports the patient-reported and health service outcomes from hospital discharge through to 90 days post-surgery (secondary trial outcomes). A 90-day follow-up period was selected because substantial recovery, adaptation to life after surgery, healthcare utilisation, and late postoperative complications occur after discharge and beyond the traditional 30-day surgical follow-up window. It was hypothesised that, compared to usual care controls, patients randomised to receive the RecoverEsupport DHI would report better quality of recovery (QoR) and quality of life (QoL), spend more days alive and at home (DAH), and have lower overall health service utilisation in the post-discharge period.

## METHODS

### Design

This study was a parallel-group, superiority randomised controlled trial designed to evaluate the effectiveness of the RecoverEsupport digital health intervention compared to usual care in patients undergoing CRC surgery. This paper reports on post-discharge outcomes collected up to 90-days post-surgery. The trial protocol and in-hospital recovery outcomes (length of hospital stay, adherence to patient-led ERAS behaviours, short-term quality of recovery) as well as a mixed-methods study reporting on intervention acceptability are available. (16–18) The trial was prospectively registered (Australian New Zealand Clinical Trials Registry ACTRN12621001533886, 10/11/2021). Ethical approval was obtained from the Hunter New England Research Ethics Committee (2019/ETH00869) and the University of Newcastle Ethics Committee (H-2015-0364) and the relevant sites. Trial findings were reported using the Consolidated Standards of Reporting Trials (CONSORT) reporting guideline. (19) All participants provided written informed consent.

### Setting

This multisite trial was conducted in two hospitals in Newcastle, NSW, Australia. The sites included a large public tertiary hospital and a private hospital co-located on the same site. Participant recruitment commenced in July 2022 (public hospital) and August 2023 (private hospital) and concluded in October 2025 in both hospitals.

### Participants and eligibility criteria

Participants were adults undergoing surgical resection for colorectal cancer, with an expected inpatient stay of at least 3 days, who had internet access, were literate in English and were deemed physically, cognitively and emotionally capable of participating in the study by the hospital staff member responsible for recruitment. Those with advanced disease (metastasis), taking opioids daily, and having surgery within 3 days were excluded.

### Recruitment

Clinical staff, including nurses and clinical trial unit personnel, screened potential participants and invited those who met the eligibility criteria to the study, either face-to-face (during peri-operative/pre-surgical appointments) or by phone (during telehealth appointments or via a dedicated recruitment call). Participants were provided with either a hard copy or an electronic version of the recruitment materials, including an invitation letter, an information sheet, and a consent form. Participants were sent up to two reminders about the study.

### Randomisation

Consenting participants were randomly assigned in a 1:1 ratio to either the intervention or control group using block randomisation, with block sizes varying between 4 and 6 to ensure balanced group allocation. Randomisation was concealed in a secure, web-based software platform (Research Electronic Data Capture – REDCap) (20,21) based on a randomisation schedule generated by an independent data scientist. Consenting participants were randomised either on completion of the online baseline survey or 3 days before their surgery, whichever occurred first. Due to the nature of the behavioural intervention, this was run as an unblinded trial.

### Usual Care Control

All participants received standard perioperative care, including routine clinic visits with relevant staff (CRC nurse, perioperative nurse, anaesthetist, and stoma nurse if required).

### The RecoverEsupport Intervention

RecoverEsupport is a DHI designed to help patients prepare for and recover from CRC surgery. The intervention was delivered via a secure website with individual logins, offering a series of modules that focused on supporting patients to adhere to the patient-led ERAS recommendations, such as early mobilisation, early resumption of food and fluids, breathing exercises and reduced opioid use. An overview of the RecoverEsupport intervention is provided in Figure 1, with further details in the protocol (16) and Supplementary File 1.

**Figure 1.**
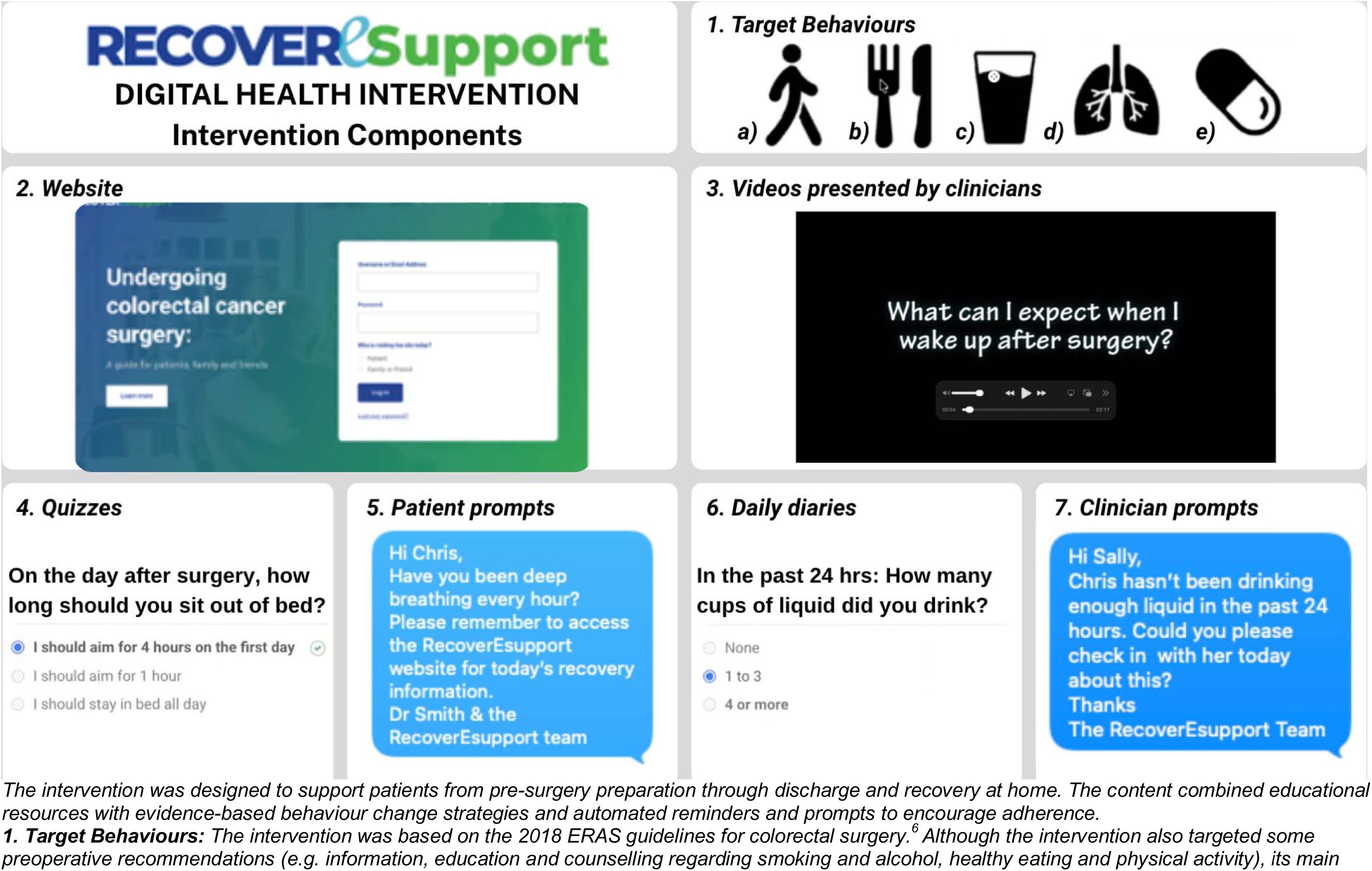
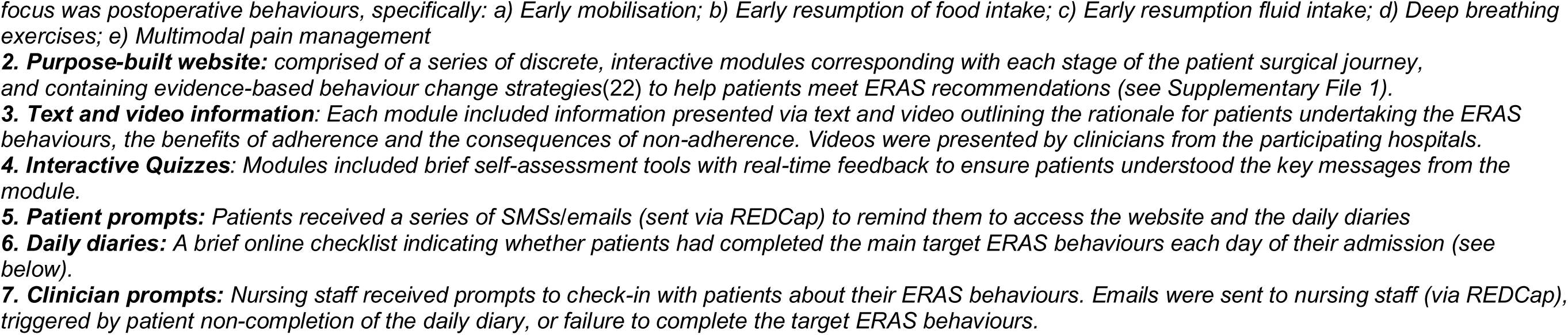
Target behaviours and main components of the RecoverEsupport Digital Health Intervention to enhance surgical recovery in colorectal cancer surgery patients. (17)

### Data collection

Baseline data, including demographic characteristics, medical history, and relevant clinical measures, were obtained immediately post-consent through an online survey completed by participants. If the participant did not complete the baseline survey before surgery, the relevant data was extracted from the medical record by staff at each participating hospital. Follow-up data were collected using online surveys at 30- and 90-days post-surgery and supplemented with information extracted from medical records (i.e. length of hospital stay, readmission length, date of death) by hospital clinical staff. All data was managed and stored securely using REDCap (20,21).

### Outcomes

#### Patient Reported Outcome Measures

##### Quality of Life (QoL)

The effectiveness of the intervention in changing participants’ QoL was assessed using the valid and reliable EORTC QLQ-C30 tool. (23,24) The summary score is recommended for use as a single, overall measure of a cancer patient’s quality of life, given its strong prognostic value for overall survival. (25)

##### Quality of Recovery (QoR)

QoR was assessed using the QoR-15 tool, the most widely reported measure of quality of recovery post-surgery. (26,27) Each of the 15-items is rated on an Likert scale (0 to 10) with higher scores indicating better quality of recovery and a change of 6 points indicating a clinically significant difference. (26–28) While the QoR-15 was developed for assessment of early postoperative recovery, it is included here as a patient-reported measure of ongoing recovery experience.

#### Health Service Outcomes

##### Number of Days Alive at Home (DAH)

DAH is a patient-centred outcome measure that quantifies the number of days a patient is alive and at home (i.e. not spending the night in a healthcare facility such as a hospital, rehabilitation centre, or nursing home) within a defined period after the index surgery date. It is calculated as DAH*_X_* = *X* days – [length of stay + readmission length + days since death]. (29) This study measured DAH at 30 and 90 days post-surgery (DAH_30/90_).

##### Number of Emergency Department (ED) Presentations

ED presentation included any visit to a hospital emergency department after colorectal surgery based on symptoms related to the original surgery. Participants used the Client Service Receipt Inventory (CSRI, see below) to self-report the number of times they had visited an ED following discharge. (30)

##### Health Service Utilisation

The Client Service Receipt Inventory (CSRI) was also used to measure the cost of health service utilisation (e.g. surgeon and other specialist appointments, ED visits, and community-based health service use). (30,31) Utilisation costs per participant were estimated from the perspective of the Australian health system, in Australian dollars ($AUD) using Medicare Benefits Schedule (MBS) data (32) and the Independent Health and Aged Care Pricing Authority (ED visits) (33).

### Statistical Analysis

Descriptive statistics were calculated using mean (SD) or median (IQR) for continuous variables and N (%) for categorical variables to report participant characteristics at baseline. Analyses were conducted according to the intention-to-treat analysis principle (unless otherwise specified). Between group differences in quality of recovery, quality of life, DAH_30_, DAH_90_ and health service utilisation were assessed independently within a Bayesian framework. A Bayesian framework is considered appropriate and more flexible than the traditional Frequentist method because it allows probabilistic inference about the direction of effects despite the small sample size. All models included intervention group (intervention/control), hospital site (public/private), presence of stoma (yes/no), and surgery type (open/laparoscopic) as fixed effects. In addition, the models for quality of life and recovery included baseline values, time, and group x time interaction as fixed effects, and participant ID as a random intercept.

No consensus exists regarding specific thresholds for interpreting posterior probabilities. Imposing fixed cut-points (e.g. p<0.05) would introduce a dichotomous framework that Bayesian methods are designed to avoid. As such, the posterior probabilities are presented and interpreted directly. As per previously published Bayesian analysis, as a guide, probabilities of superiority exceeding 0.90 and 0.95 can be viewed as moderate and stronger support for intervention superiority respectively. (34)

The following distributions were used to estimate the effects: Gaussian (normal/linear) - EORTC QLQ-C30, Quality of Recovery; Poisson – DAH_30_; Negative binomial – DAH_90_, Health service utilisation.

### Missing data

Missing data was imputed using multiple imputation in the ‘mice’ package. (35) Twenty imputations were generated with the fully conditional specification and propensity mean matching methods. Imputations were combined using brm_multiple in the ‘brms’ package.

### Sample size

The sample size calculation was based on the primary outcome of length of hospital stay (reported elsewhere). It was calculated that 167 participants per arm would provide 80% power to detect a between-group difference of 2.5 days, assuming 75% eligibility, 85% consent, and 10% attrition.

### Protocol Amendment

To address low recruitment, the requirement for participants to complete the baseline survey was removed to reduce participant burden and facilitate enrolment.

## RESULTS

Across both hospitals, 180 patients were screened for eligibility, 28 of whom were not invited due to missed recruitment opportunities, and 53 of whom were deemed ineligible (see Figure 2 for the CONSORT Flow Diagram) leaving 99 invited and eligible patients. Recruitment was stopped prior to reaching the target due to the funding period ending. Fifty-seven participants consented (58% consent rate), with 28 randomised to RecoverEsupport (intervention) DHI and 29 to usual care (control). The age and the gender split between consenters and non-consenters were similar. The 30-day follow-up data were provided by 81% of participants (46/57; 21 intervention and 25 control participants), and 90-day follow-up data were provided by 75% of participants (43/57; 18 intervention and 25 control participants). Three intervention participants withdrew from the study, citing a lack of interest and/or time to complete the follow-up surveys.

**Figure 2.**
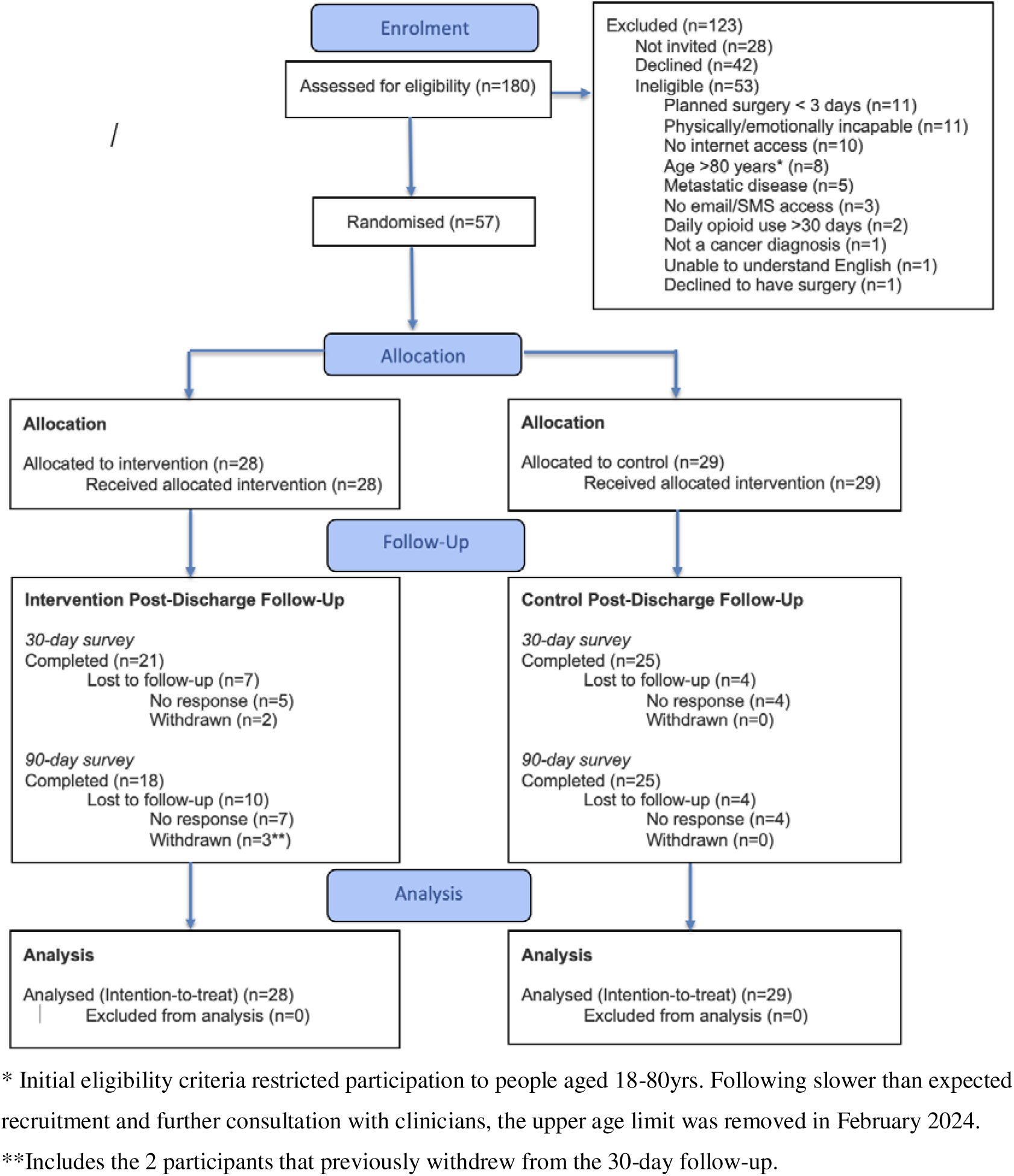
CONSORT flowchart showing participant progressing through the RecoverEsupport RCT. (17)

### Baseline Characteristics

The participants had a mean age of 65 years (SD = 11 years); 54% were female; and 86% were born in Australia. Baseline characteristics were broadly comparable across groups, with the exception of ASA, with the intervention group having a higher proportion of participants with poorer general health (ASAIII: 75% vs 46%) (see Table 1).

**Table 1:** Characteristics of intervention and control participants and the overall sample in the RecoverEsupport RCT. (**17**)

| **Characteristic** | **Available n<sup>1</sup>** | **Intervention<br>N=28** | **Control<br>N=29** | **Overall<br>N = 57** |
|---|---|---|---|---|
| Age in years, mean (SD) | 57 | 66 (12) | 63 (10) | 65 (11) |
| Gender – Female*, n (%) | 57 | 16 (57%) | 15 (52%) | 31 (54%) |
| Country of birth – Australia*, n (%) | 57 | 23 (82%) | 26 (90%) | 49 (86%) |
| Aboriginal &/or Torres Strait Islander*, n (%) | 56 | 1 (3.6%) | 0 (0%) | 1 (1.8%) |
| Language spoken at home - English*, n (%) | 57 | 26 (93%) | 27 (93%) | 53 (93%) |
| Relationship status – In a relationship*, n (%) | 56 | 21 (75%) | 23 (82%) | 44 (79%) |
| Higher education level, n (%) | 31 |  |  |  |
| ≤Year 10 |  | 4 (33%) | 4 (21%) | 8 (26%) |
| Year 12 |  | 1 (8.3%) | 0 (0%) | 1 (3.2%) |
| Trade/vocational |  | 4 (33%) | 9 (47%) | 13 (42%) |
| University |  | 3 (25%) | 6 (32%) | 9 (29%) |
| Living situation - Lives with others*, n (%) | 45 | 16 (80%) | 23 (92%) | 39 (87%) |
| Employment status, n (%) | 30 |  |  |  |
| Paid employment (incl. on sick leave) |  | 5 (42%) | 8 (44%) | 13 (43%) |
| Retired and disability pension |  | 6 (50%) | 9 (50%) | 15 (50%) |
| Not paid employment |  | 1 (8.3%) | 1 (5.6%) | 2 (6.7%) |
| Remoteness – Major city *, n (%) | 57 | 16 (57%) | 18 (62%) | 34 (60%) |
| Private health insurance - Yes*, n (%) | 57 | 15 (54%) | 18 (62%) | 33 (58%) |
| Internet usage – Daily (vs less often)*, n (%) | 31 | 12 (100%) | 18 (95%) | 30 (97%) |
| **Cancer and surgical characteristics** |  |  |  |  |
| ASA Physical Status Classification, n (%) | 56 |  |  |  |
| ASA I |  | 0 (0%) | 2 (7.1%) | 2 (3.6%) |
| ASA II |  | 7 (25%) | 13 (46%) | 20 (36%) |
| ASA III |  | 21 (75%) | 13 (46%) | 34 (61%) |
| Previous major surgery - Yes*, n (%) | 31 | 7 (58%) | 9 (47%) | 16 (52%) |
| Presence of stoma – Yes*, n (%) | 57 | 11 (39%) | 11 (38%) | 22 (39%) |
| Surgery Type – Laparoscopic (vs open)*, n (%) | 57 | 19 (68%) | 22 (76%) | 41 (72%) |
| Hospital Type – Public (vs Private)*, n (%) | 57 | 13 (46%) | 14 (48%) | 27 (47%) |
| Surgical site – Bowel (vs Rectal) n (%) | 57 | 16 (57%) | 18 (62%) | 34 (60%) |

<sup>1</sup> 54% of participants completed baseline (as the requirement to complete the baseline survey was removed in September 2023 in order to increase recruitment rates). Missing data was extracted, where available from the medical record.
\* Item coded dichotomously

#### PATIENT-REPORTED OUTCOME MEASURES

##### Quality of Life

At 30 days, the adjusted mean difference between groups was +5.42 (95% CrI (0.56, 10.26) with a probability of superiority of 0.986, providing strong evidence of an intervention effect. (See Table 2). At 90 days, the adjusted mean difference between groups was +3.85 (95% CrI −1.06, 8.68) with a probability of superiority of 0.939, suggestive of moderate evidence of an intervention effect.

**Table 2:** Post-Discharge outcomes at 30- and 90-days post-discharge from the RecoverEsupport RCT.

|  |  | **Crude Results** |  | **Model Results** |  |
| **Outcome** | **Time from surgery** | **Intervention<br>(RecoverEsupport)** | **Control<br>(Usual Care)** | **Estimate (95% CrI)<sup>1</sup>** | **Pr(Superiority)** |
|---|---|---|---|---|---|
| **PROMS** |  |  |  |  |  |
| Quality of Life (QLQ-C30)<br>(mean (N, SD)) | Baseline | 83.59 (16, 14.14) | 88.81 (20, 8.15) |  |  |
|  | 30 days | 82.04 (19, 9.92) | 79.53 (24, 12.65) | MD = 5.42 (0.56, 10.26) | 0.986 |
|  | 90 days | 87.2 (18, 13.01) | 85.96 (22, 11.82) | MD = 3.85 (-1.06, 8.68) | 0.939 |
| Quality of Recovery (QoR-15)<br>(mean (N, SD)) | Baseline | 114.12 (8, 17.34) | 123.47 (15, 20.2) |  |  |
|  | 30 days | 120.76 (17, 16.47) | 118.87 (23, 21.48) | MD = 3.99 (-5.25, 13.32) | 0.802 |
|  | 90 days | 121.75 (12, 18.59) | 125.9 (20, 18.28) | MD = -1.87 (-12.03, 8.48) | 0.358 |
| **Health Service Outcomes** |  |  |  |  |  |
| Days Alive at Home (DAH)<br>(median (N, IQR)) | 30 days | 23 (28, 17.75-26) | 24 (29, 21-25) | RR = 0.95 (0.79, 1.13) | 0.263 |
|  | 90 days | 83 (28, 77.75-85.25) | 84 (29, 80-85) | RR = 0.9 (0.63, 1.3) | 0.282 |
| Emergency Department (ED) presentations (count) | 30 days | 1 (28) | 2 (29) | - | - |
|  | 90 days | 1 (28) | 2 (29) | - | - |
| Health service utilisation<sup>3</sup><br>(median (N, IQR)) | 90 days | \$253 (18, \$176-\$959) | \$337 (25, \$182-\$1025) | RR = 1.24 (0.55, 2.76) | 0.294 |

<sup>1</sup> The model results are from the Bayesian analyses using the imputed data. All models included intervention group (intervention/control), hospital site (public/private), presence of stoma (yes/no), and surgery type (open/laparoscopic) as fixed effects QLQ and QoR-15 models also adjusted for baseline values**.** Mean differences or rate ratios were reported with 95% credible intervals (CrI) based on the highest posterior density and the one-sided probability that the intervention was superior (Pr(Superiority)). Posterior samples were drawn using the No-U-Turn Sampler (NUTS) implemented in the brms R package using four chains with a minimum of 5000 iterations and 5000 warm-ups per chain. (36) Weakly informative to minimally informative priors were specified for the effects (Normal(0, 1000) for Gaussian distributions, Normal(0,10) for

##### Quality of Recovery

At 30 days, the estimated mean difference between groups was +3.99 QoR-15 points (95% CrI −5.25, 13.32) with a probability of superiority of 0.802, indicating weak evidence of an intervention benefit, with considerable uncertainty regarding the magnitude and direction of the true effect. At 90 days, the estimated mean difference between groups was −1.87 QoR-15 points (95% CrI −12.03, 8.48) with a probability of superiority of 0.358 indicating little evidence of a beneficial effect on this measure in the longer-term.

#### HEALTH SERVICE OUTCOMES

##### Days Alive and at Home (DAH)

The median number of days alive and at home was between similar intervention and control groups at both 30- and 90-days post-surgery. At 30 days, the intervention group had a median DAH of 23 days (IQR 17.75–26) compared with 24 days (IQR 21–25) in the control group, with a rate ratio of 0.95 (95% CrI 0.79–1.13) i.e. the count of DAH was 5% lower for the intervention compared to control. At 90 days, median DAH was 83 days (IQR 77.75–85.25) in the intervention group and 84 days (IQR 80–85) in the control group, with a rate ratio of 0.90 (95% CrI 0.63–1.30). At 30- and 90-days respectively, the probability of superiority was 0.263 and 0.282. As such, at both time points, there was little to no evidence of intervention superiority on this measure.

##### Emergency Department (ED) Presentations

Emergency department presentations following surgery were uncommon. Owing to the sparse number of events, results are presented descriptively with no between-group statistical comparisons performed. One intervention participant and two control participants presented to the emergency department in the 30-day period following their surgery. There were no further presentations in the 90-day period post-surgery.

##### Health Service Utilisation

In the 90-day period post discharge, the median expenditure was AUD$253 (IQR=$171, $1024) in the intervention group and AUD$337 (IQR=$182,$1025) in the control group. The highly skewed data generated considerable uncertainty around estimates with the intervention group estimated to have 24% higher expenditure relative to the control group (rate ratio 1.24, 95% CrI 0.55–2.76). The posterior probability that the intervention was superior (i.e. had lower expenditure) to the control group was 0.294, indicating little to no evidence of a beneficial effect of the intervention on expenditure.

## DISCUSSION

The findings from this RCT provided mixed support for the study hypotheses regarding the post-discharge outcomes. Given the trial was substantially underpowered relative to the original target sample size, findings should be considered exploratory. Relative to usual care controls, participants who were allocated to receive the RecoverEsupport digital health intervention had higher quality of life at both 30- and 90-days follow-up, and the strength of the evidence for intervention superiority at each timepoint was strong and moderate respectively. There appeared to be little to no evidence of a beneficial effect of RecoverEsupport for the health service outcomes, including Days Alive and at Home (DAH) and health service utilisation.

The between-group differences in quality of life at both 30- and 90-days warrant contextualisation. While it is difficult to determine a cut-point for a clinically meaningful QoL increase, systematic review findings suggest that increases of 0.5 of a standard deviation of the baseline value are likely to be clinically meaningful. (37) A difference of approximately that magnitude was observed here at the 30-day follow-up (0.5 baseline SD ∼ 5.75 QLQ-C30 points). The only other DHI evaluation to investigate QoL post colorectal surgery found no difference between control and intervention at either 2-weeks or 6-weeks post-surgery. (13)

The overall results pattern is similar to a pilot RCT of a related digital health intervention. (38,39) RecoverEsupport Breast was developed for patients having breast cancer surgery, and was based on this original intervention. Results from a small pilot study also found strong and moderate evidence respectively that the digital intervention yielded higher QLQ-C30 scores at 30- and 90-days post surgery. (38) Given these similar findings with breast cancer patients, further investigation with other patient groups may be warranted.

This RCT produced no evidence that the RecoverEsupport intervention improved health service outcomes for patients. There was no difference observed in Days alive and at home. Given the very low rate of re-admissions and given there were no deaths during the follow-up period, this DAH figure is largely dependent on the Length of Hospital Stay, which as previously reported, did not differ between groups. (17) The data for health service use were highly skewed, so while the median usage cost for the intervention group appeared lower than controls, the reverse was true for the means. It is likely that health service use following cancer diagnosis and surgery is dependent on a wide range of factors such as disease severity, additional treatments and associated complications, comorbidities, and ongoing care needs rather than solely how optimal the surgical recovery is. (40) As such, post-discharge health service utilisation may represent a relatively distal outcome of ERAS adherence. More proximal economic outcomes, such as the cost of the index hospital admission and immediate postoperative care, may provide a more sensitive assessment of the economic impact of interventions designed to improve ERAS adherence and should be investigated in future studies.

There are several strengths of this study, including its robust RCT design, use of established and validated measures, assessment of a variety of outcomes (patient reported outcomes and health service outcomes) and relatively high rates of follow-up. The inclusion of both private and public hospital settings increases the generalisability of the results. To our knowledge, this study provides one of the longest follow-up periods reported in an RCT assessing a digital health intervention to support recovery from colorectal surgery. Furthermore, the intervention is the first DHI targeting colorectal surgery to be developed based on the principles of behavioural science and using evidence-based behaviour change strategies. (11)

There were, however, also several limitations. Recruitment challenges meant that the sample was smaller than anticipated. The protocol amendment allowing participants to skip the baseline survey improved recruitment, but resulted in missing demographic data for some participants. Despite randomisation, a higher proportion of the intervention group relative to the control group had poorer health at baseline (as evidenced by the ASA breakdown), however, they were fairly evenly balanced with respect to other characteristics. The models did not adjust for ASA due to the limited sample size and risk of over-fitting. There was also differential attrition between the groups at follow-up. The small sample size also meant that for ED presentations there were not enough observations to permit statistical analysis and so these were presented descriptively. The QoR-15 was originally developed to assess early postoperative recovery and its performance over longer follow-up periods is less well established. Future research should investigate how to deliver this intervention at scale (for example, embedding in existing electronic health record system) and whether these findings are sustained when the intervention is implemented at scale.

## Conclusion

This RCT with 57 Australian colorectal surgery patients found moderate to strong Bayesian evidence that patients randomised to receive the RecoverEsupport digital health intervention had higher quality of life at 90- and 30-days respectively. Little to no evidence was found that the intervention was superior in terms of post-discharge quality of recovery or health service outcomes (days alive and at home, ED visits and health service utilisation). Further investigation of RecoverEsupport is warranted to determine whether improvements in Quality of Life are observed when implemented at scale, and to determine if the potential benefits transfer across different types of surgery.

## Sources of Funding for Research and/or Publication

This work is supported by a National Health & Medical Research Council Partnership grant [APP1169822] with the Hunter New England Local Health District, as well as by in-kind contributions from the Hunter Medical Research Institute, Hunter New England Local Health District and Newcastle Private Hospital. RW was received salary support from a Cancer Institute NSW Early Career Fellowship [2021/ECF1355]. The NHMRC had no role in the design of the study or any role during its execution, analyses, interpretation of the data, or dissemination.

## Data Availability Statement

Data will be available upon request.

## Data Availability

All data produced in the present study are available upon reasonable request to the authors (and pending ethical approval)

