## Supplementary File 1 for "Post-discharge patient reported and health service outcomes following colorectal cancer surgery: Secondary outcomes from the RecoverEsupport randomised controlled trial"

### Supplementary File 1. Behaviour change strategies used in the RecoverEsupport intervention [1]

| Behaviour change strategy | Description of strategy | Application within the RecoverEsupport intervention |
| --- | --- | --- |
| *Strategies to enhance intervention engagement* | | |
| Prompts/cues | Use of environmental or social stimulus to trigger engagement with a target behaviour at an appropriate time or context | • **Clinician endorsement:** participants received a “prescription letter” from their surgeons recommending the use of the RecoverEsupport intervention, intented to legitimise and encourage engagement.<br>• **Automated reminders:** Personalised SMS/emails reminders sent pre- and post-operatively to prompt access to the platform and completion of daily diaries during the inpatient stay.<br>• **Provision of device:** Participants without access to a suitable device were provided with a tablet during their hospital admission to facilitate intervention use.<br>• **Clinician alerts:** Participant responses indicating distress or non-adherence to ERAS recommendations generated automated email alerts to the nurse, prompting follow up.<br>• **Questions:** at the end of each module, participants were prompted to record questions for their care team. Questions were saved within the platform and emailed to the participant and/or nurse, with encouragement to bring them to clinical appointments.<br>• **Post-discharge prompts: At discharge, p**atients received information on common postoperative symptoms and management strategies. They also received an email/SMS reminder to book a GP follow-up appointment two weeks after discharge. |
| Social support | Facilitation or encouragement of assistance from others to support behaviour change | • **Support person access:** a nominated support person was given access to the RecoverEsupport website upon consent given by both participant and the support person.<br>• **GP involvement:** a standardised information sheet outlining general postoperative care needs for the patient was sent to the participant’s GP, with copies also sent to the participant/support person. |
| *Strategies to motivate behaviour change* | | |
| Credible source | Delivery of information about the behaviour from a trusted and credible source | Educational content is delivered via videos presented by members of the treating clinical team (including surgeons, anaesthetists and stoma nurses) alongside patient experience videos featuring individuals with lived experience of colorectal surgery. |
| Framing/reframing | Encouraging adoption of a new perspective on behaviour | The intervention promotes a view of patients as active contributors to their own recovery. Participants are encouraged to reflect on their personal motivations for engaging with the program to view ERAS behaviours as tools to optimise recovery outcomes. |

| | | |
|---|---|---|
| | to influence motivation and emotional responses about it | |
| Information about health consequences | Provision of information about the benefits and risks associated with performing or not performing the target behaviour | Written and video-based content explains the rationale for patient-led ERAS behaviours, highlighting the benefits of adherence and potential consequences of non-adherence (e.g., prolonged opioid used delaying return of bowel function) |
| *Strategies to enact behaviour change* | | |
| Self-monitoring of behaviour | Enabling individuals to track and record their own behaviour | • **Daily diary:** During the postoperative inpatient period, participants were prompted via SMS/email to use the platform to record behaviours relevant to recovery (e.g., early mobilisation, eating and drinking, breathing exercises and opioid minimisation). |
| Feedback on behaviour | Provision of tailored feedback based on performance of the behaviour | • **Automated feedback:** The platform provides personalised feedback in response to diary entries (e.g., progress with mobilisation).<br>• **Clinical follow-up:** non-adherence to key patient-led ERAS behaviours in each diary triggers alerts to the nurses, enabling targeted follow-up to identify and address barriers.<br>• **Interactive quizzes:** Short self-assessment activities with real-time feedback are embedded within the modules to reinforce understanding of key patient-led ERAS behaviours, their importance for recovery, and practical actions patients can take (e.g., appropriate frequency of sitting/getting up from bed) |
| Instruction and demonstrations of how to perform the behaviour | Provide clear guidance and observable examples of how to perform the behaviours | Participants receive step-by-step instructions via text, diagrams, and videos demonstrating target behaviours (e.g., breathing exercises) and outlining what to expect at different stages of the surgical and recovery journey, including perioperative experiences. |
